# State School Cellphone Laws, Bullying, and Mental Health

**DOI:** 10.64898/2026.12.08.26369838

**Authors:** Chuka Emezue

## Abstract

**Background:** By 2026, most US states had restricted student cellphone use in schools, partly to reduce cyberbullying and improve adolescent mental health. Student-reported evidence on the first statewide restrictions is lacking.

**Methods:** We analyzed the combined state Youth Risk Behavior Survey, 2015 to 2025, for 26 states (532,805 students). Four states (Indiana, Louisiana, South Carolina, and Virginia) had statewide restrictions in force before the spring 2025 survey, with 22 comparison states. Difference-in-differences models with state and year fixed effects compared changes in 8 outcomes covering sadness, suicidal ideation and behavior, bullying, and school safety. The primary comparison was 2023 versus 2025, with exact randomization inference, test-inverted 95% confidence intervals, and simulated minimum detectable effects.

**Results:** Estimates favored law states on all 8 outcomes, with wide confidence intervals. Persistent sadness fell 2.1 percentage points more in law states (95% CI, −6.2 to 2.2; P = .27) and electronic bullying 1.5 points more (95% CI, −5.0 to 2.6; P = .36). Only missing school because of feeling unsafe was nominally significant (−3.4 points; 95% CI, −6.3 to −0.7; P = .02). Minimum detectable effects ranged from 3.8 to 6.5 points, an exploratory global test was not significant (P = .12), and several estimates reversed when Indiana was removed. All-year models were sensitive to the choice of baseline years.

**Conclusions:** After initial implementation, statewide school cellphone restrictions were not followed by detectable improvements in student-reported bullying or mental health relative to other states. Later survey cycles, with more states exposed, may permit better-powered evaluations.

## Introduction

Since 2023, US states have moved to limit student cellphone use in school, and by February 2026, 41 states had a law or policy in place.^1,2^ Studies in England and Iceland found no association between school phone restrictions and mental health,^3,4^ and 2 US working papers found no early benefit.^5,6^ To our knowledge, no prior study has used student-reported state surveillance data collected after statewide laws took effect. This study used the 2025 state Youth Risk Behavior Survey (YRBS) for that test.

## Methods

The analysis used the CDC combined state YRBS file for 2015 to 2025 and included the 26 states with a 2025 survey and at least 1 earlier survey (532 805 students).^7^ Four of these states had a statewide restriction in force before the spring 2025 survey, namely Indiana (July 2024), Louisiana (2024 to 2025 school year), South Carolina (January 2025), and Virginia (January 2025). The other 22 states, whose laws took effect later, were nonbinding, or long predated the study period, were comparisons (eTable 1 in the Supplement). Florida, an early adopter, is not in the public file. The 8 outcomes covered sadness, suicidal ideation and behavior, bullying, and school safety (Table).

Difference-in-differences models of weighted state prevalence with state and year fixed effects compared changes in law and comparison states, as in earlier YRBS policy evaluations.^8^ The primary comparison was 2023, the last survey before the laws, versus 2025, among states surveyed in both years. Standard errors are unreliable when few states adopt a policy,^9^ so 2-sided P values came from exact randomization inference, which reassigns the law to every possible set of the same number of states, and 95% CIs came from inverting this test. Minimum detectable effects with 80% power were simulated. The analysis was not preregistered. The 2023 comparison was made primary after initial all-year models proved sensitive to the choice of baseline years. Sensitivity analyses removed individual states and comparison states that enacted laws in 2025, and an exploratory global test combined 7 outcomes (eMethods in the Supplement). Analyses used Python, version 3; primary estimates and randomization P values were reproduced in R, version 4.5. The data are public and deidentified, and the study did not constitute human subjects research under Rush University policy. The report follows the STROBE guideline.

## Results

The primary comparison included 2 or 3 law states (South Carolina had no 2023 survey, and Indiana lacked the suicide attempt item) and 15 to 20 comparison states. Prevalence fell in both groups (Figure). Estimates favored law states on all 8 outcomes, but confidence intervals were wide (Table). Persistent sadness fell 2.1 points more in law states (95% CI, −6.2 to 2.2; P = .27), and electronic bullying 1.5 points more (95% CI, −5.0 to 2.6; P = .36). Missing school because of feeling unsafe was nominally statistically significant (−3.4 points; 95% CI, −6.3 to −0.7; P = .02), but law states began with a higher 2023 level (16.3% vs 11.8%). The global test was not significant (P = .12).

**Figure.**
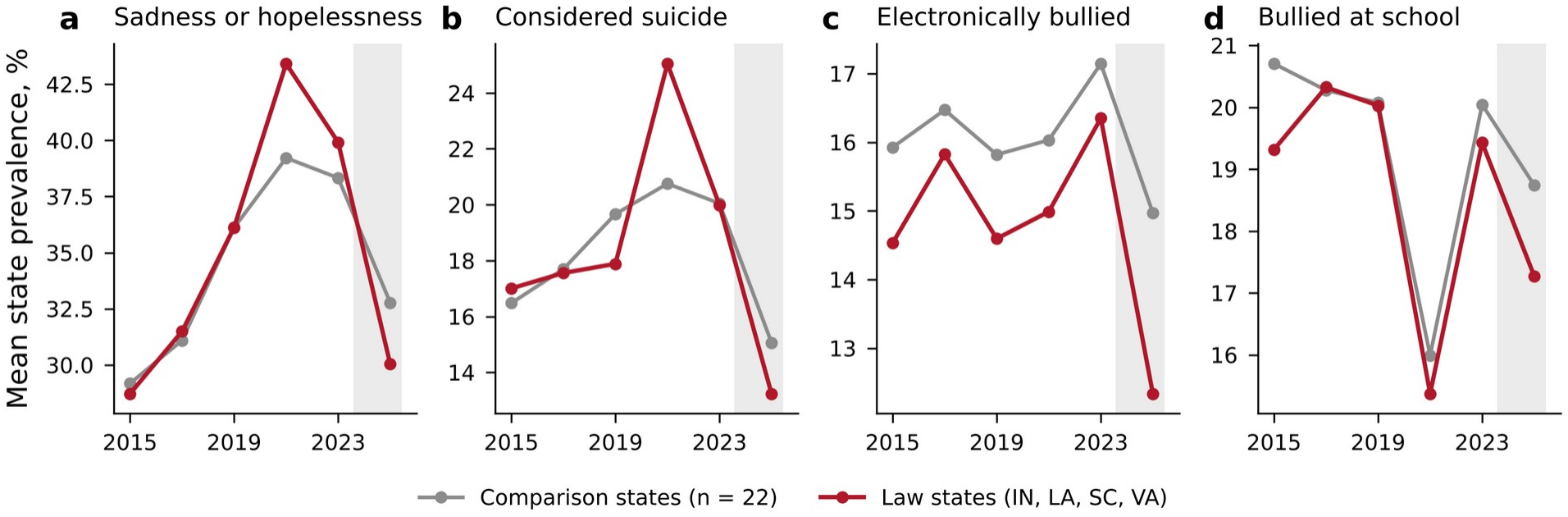
Prevalence of Mental Health and Bullying Outcomes in Law States and Comparison States, State YRBS 2015 to 2025. Lines show the unweighted mean of weighted state prevalences in the 4 law states (Indiana, Louisiana, South Carolina, and Virginia) and 22 comparison states. The states contributing in each year vary with state survey participation; South Carolina had no 2023 survey. The shaded band marks 2025, the first survey after statewide restrictions took effect. These descriptive trajectories reflect changing state participation across survey cycles and should not be read as evidence of parallel trends before the laws. YRBS indicates Youth Risk Behavior Survey.

**Table 1.**
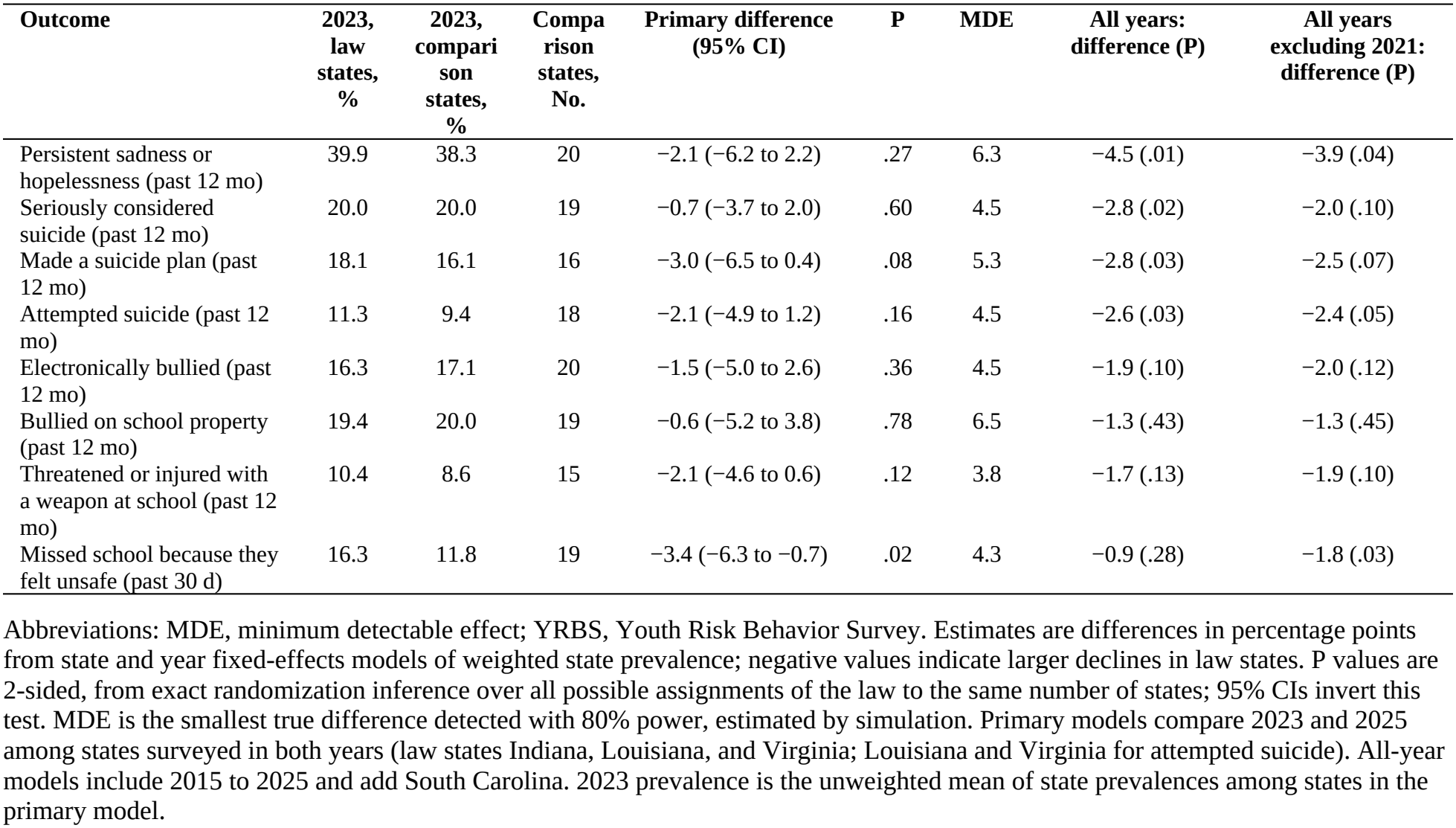
Difference in 2023 to 2025 Change in Prevalence Between Law States and Comparison States, State YRBS.

Estimates for suicidal ideation and bullying were sensitive to the inclusion of Indiana. Without it, they became positive (0.4 to 1.6 points), whereas removing Louisiana or Virginia left them negative or near zero. Other sensitivity analyses appear in eTable 2 in the Supplement. All-year models gave larger estimates for sadness and suicidal ideation (−4.5 and −2.8 points; P = .01 and .02), which shrank when the panel was limited to states surveyed every year from 2019 to 2025 (sadness, −3.3; P = .14).

## Discussion

After initial implementation of statewide restrictions, student-reported bullying and mental health did not improve detectably more in adopting states. Potentially meaningful benefits remain possible; simulated minimum detectable effects at 80% power ranged from 3.8 to 6.5 percentage points, and several estimates were sensitive to the inclusion of Indiana. Bullying, the most direct proposed pathway, changed little. These results agree with earlier studies.^3-6^

The study has limitations. Few states had adopted restrictions, laws and enforcement differed, and state YRBS participation is uneven. Estimates assume parallel underlying trends, and randomization inference assumes any set of states could equally have adopted; nonrandom adoption may violate both. Only 1 survey followed the laws, and most outcomes covered 12 months that began before the laws took effect, so exposure was partial. A national study of lockable phone pouches found suggestive evidence of lower well-being in the first year and improvement later.^5^ With 8 outcomes, the single nominal result may reflect chance, a higher baseline, or a 30-day recall period that fell more fully under the laws. About 20 more states adopted restrictions in 2025,^1^ so later YRBS cycles may permit a stronger test. Until then, population evidence is insufficient to establish that these laws reduce bullying or improve mental health, and schools should keep strengthening mental health services that reach students affected by violence.^10^

## Declarations

### Ethics

The study used public, deidentified CDC data. CDC administers the Youth Risk Behavior Survey under its institutional review board approval with anonymous, voluntary participation. This secondary analysis did not constitute human subjects research under Rush University policy.

### Funding

None.

### Competing interests

None reported.

### Data availability

The combined state YRBS data are publicly available from CDC at https://www.cdc.gov/yrbs/data/index.html. Analysis code and the state policy classification dataset are available from the author and will be deposited in a public repository.

### Use of AI

During the preparation of this work, the author used Claude (Anthropic) to write and run analysis code, extract the public data files, and draft and edit text. The author reviewed and verified all code, outputs, and text and takes full responsibility for the content.

### Reporting

This study followed the STROBE reporting guideline for cross-sectional studies.

---

**eTable 1.** Statewide School Cellphone Laws and Policies in Law States and Comparison States Before the Spring 2025 Youth Risk Behavior Survey.

| **State** | **Instrument** | **Requirement** | **In force** |
|---|---|---|---|
| Indiana | Senate Enrolled Act 185 (2024); Ind. Code 20-26-5-40.7 | Each school corporation and charter school must prohibit student use of wireless communication devices during instructional time, with exceptions | July 1, 2024 |
| Louisiana | Act 313 (SB 207, 2024 Regular Session); La. R.S. 17:239(A) | No student may possess an electronic telecommunication device on his or her person throughout the instructional day | 2024 to 2025 school year |
| South Carolina | FY 2024 to 2025 Appropriations Act proviso 1.103; State Board of Education model policy adopted September 3, 2024 | Districts must implement a policy prohibiting student access to personal electronic devices during the school day to receive State Aid to Classrooms funds | January 2025 |
| Virginia | Executive Order 33 (July 9, 2024); Virginia Department of Education guidance (September 2024) | School divisions must adopt cellphone-free education policies | January 1, 2025 |
| **Comparison state** | **Statewide laws or policies identified (enacted; in effect or first applicable)** | **Coding for spring 2025** |  |
| Arizona | HB 2484 (signed April 14, 2025; general effective date after the 2025 session) | No new qualifying restriction before the spring 2025 survey |  |
| California | AB 272 (2019, permits district limits); AB 3216 (2024, district policies required by July 1, 2026); AB 962 (2025) | No new qualifying restriction before the spring 2025 survey |  |
| Delaware | Pilot funding for phone pouches in a small number of schools (2024); SB 106 district policy requirement (passed 2026) | No new qualifying restriction before the spring 2025 survey (voluntary pilot) |  |
| Hawaii | Board of Education policy (February 2026) | No new qualifying restriction before the spring 2025 survey |  |
| Illinois | SB 2427 (2026) | No new qualifying restriction before the spring 2025 survey |  |
| Kentucky | KRS 158.165 (amended 2000, district policy on device use during instructional time); HB 208 (signed March 26, 2025; effective June 27, 2025) | Longstanding policy requirement throughout the study period; no new qualifying restriction before the spring 2025 survey |  |
| Massachusetts | None identified | No new qualifying restriction before the spring 2025 survey |  |
| Michigan | HB 4141 (signed February 10, 2026; 2026 to 2027 school year) | No new qualifying restriction before the spring 2025 survey |  |
| Mississippi | None identified | No new qualifying restriction before the spring 2025 survey |  |
| Missouri | SB 68 (signed July 2025; 2025 to 2026 school year) | No new qualifying restriction before the spring 2025 survey |  |
| Montana | None identified | No new qualifying restriction before the spring 2025 survey |  |
| Nevada | AB 138 (2003, district policy limiting device use during instruction); SB 444 (signed May 28, 2025) | Longstanding policy requirement throughout the study period; no new qualifying restriction before the spring 2025 survey |  |
| New Hampshire | HB 2 (signed June 30, 2025) | No new qualifying restriction before the spring 2025 survey |  |
| New Mexico | SB 11 (signed April 10, 2025; effective July 1, 2025; policies by August 1, 2025) | No new qualifying restriction before the spring 2025 survey |  |
| New York | S 3003 and S 3006, state budget (May 2025; 2025 to 2026 school year) | No new qualifying restriction before the spring 2025 survey |  |
| North Dakota | HB 1160 (signed April 25, 2025; effective August 1, 2025) and SB 2354 (2025) | No new qualifying restriction before the spring 2025 survey |  |
| Oklahoma | SB 139 (signed April 2025; 2025 to 2026 school year) and SB 1129 (2025) | No new qualifying restriction before the spring 2025 survey |  |
| South Dakota | None identified | No new qualifying restriction before the spring 2025 survey |  |
| Utah | Governor letter encouraging phone-free classrooms (January 2024); SB 178 (signed March 25, 2025; effective July 1, 2025) | No new qualifying restriction before the spring 2025 survey (letter nonbinding) |  |
| Vermont | H 480 (signed June 27, 2025) | No new qualifying restriction before the spring 2025 survey |  |
| West Virginia | HB 2003 (passed April 10, 2025; effective July 9, 2025; 2025 to 2026 school year) | No new qualifying restriction before the spring 2025 survey |  |
| Wisconsin | AB 2 (signed October 31, 2025; policies by July 1, 2026) | No new qualifying restriction before the spring 2025 survey |  |

Comparison states were the other 22 states in the public combined state YRBS file with a 2025 survey and at least 1 earlier survey: Arizona, California, Delaware, Hawaii, Illinois, Kentucky, Massachusetts, Michigan, Missouri, Mississippi, Montana, North Dakota, New Hampshire, New Mexico, Nevada, New York, Oklahoma, South Dakota, Utah, Vermont, Wisconsin, and West Virginia. Laws in these states took effect after the spring 2025 survey, were nonbinding, or long predated the study period, and were coded as having no new qualifying restriction before the spring 2025 survey. Sources: enrolled bill texts and digests from the Indiana General Assembly and Louisiana Legislature, the South Carolina Department of Education Free to Focus page, and the Virginia Department of Education Cell Phone-Free Education page.
Sources: National Conference of State Legislatures database of enacted school cellphone legislation and Ballotpedia, both accessed December 8, 2026, checked against state legislature records for Kentucky, New Mexico, North Dakota, West Virginia, Arizona, and Delaware. The NCSL entries for Delaware appear to transpose 2 bills; the statewide district policy requirement is SB 106, passed in 2026, and the 2024 measure funded a voluntary pilot. Hawaii, Massachusetts, Mississippi, Montana, and South Dakota had no statewide law or binding policy in either source before the spring 2025 survey. The spring 2025 survey was fielded before any 2025 law in a comparison state took effect or applied to a school year. Sensitivity analyses excluding these states are in eTable 2. A dataset of these classifications with links to each source is available with the analysis code (see the data availability statement).

**eTable 2.** Sensitivity Analyses of Estimated Differences in Prevalence Change, Percentage Points (Randomization P Value)

| **Outcome** | **Primary** | **Without Indiana** | **Without Louisiana** | **Without Virginia** | **Without Delaware** | **Without Utah** | **Without 13 states with 2025 laws** | **Balanced panel 2019 to 2025** |
|---|---|---|---|---|---|---|---|---|
| Persistent sadness or hopelessness | −2.1 (.27) | −0.8 (.71) | −3.9 (.12) | −1.6 (.48) | −2.0 (.31) | −2.0 (.31) | −2.7 (.35) | −3.3 (.14) |
| Seriously considered suicide | −0.7 (.60) | 0.4 (.83) | −1.6 (.28) | −0.9 (.60) | −0.7 (.60) | −0.8 (.58) | −0.6 (.79) | −1.8 (.24) |
| Made a suicide plan | −3.0 (.08) | −1.6 (.31) | −3.2 (.14) | −4.1 (.05) | −3.0 (.09) | −3.1 (.07) | −3.0 (.18) | NA |
| Attempted suicide | −2.1 (.16) | NA | 0.3 (.90) | −4.5 (.05) | −2.2 (.16) | −2.2 (.16) | −1.7 (.33) | NA |
| Electronically bullied | −1.5 (.36) | 1.6 (.33) | −3.4 (.11) | −2.9 (.16) | −1.6 (.37) | −1.7 (.33) | −1.8 (.51) | 0.1 (.93) |
| Bullied on school property | −0.6 (.78) | 1.0 (.68) | −2.9 (.25) | 0.1 (.99) | −0.6 (.78) | −0.8 (.73) | −0.9 (.78) | 0.2 (.91) |
| Threatened or injured with a weapon at school | −2.1 (.12) | −1.1 (.41) | −1.7 (.26) | −3.4 (.04) | −2.0 (.12) | −2.1 (.12) | −1.3 (.33) | NA |
| Missed school because they felt unsafe | −3.4 (.02) | −4.2 (.03) | −2.2 (.17) | −3.7 (.03) | −3.6 (.02) | −3.4 (.03) | −3.5 (.07) | NA |

Each cell shows the difference in change between law and comparison states in percentage points, with the 2-sided randomization P value in parentheses; negative values indicate larger declines in law states. NA indicates that the analysis was not estimable: Indiana did not ask about suicide attempts, and the balanced panel was estimated only for the 4 outcomes asked in every cycle by enough states. Unlike the other columns, which compare 2023 with 2025, the balanced-panel column uses all 4 cycles (2019, 2021, 2023, and 2025) among states surveyed in every cycle: a 2-way fixed-effects model with state and year fixed effects and a law-state by 2025 indicator (Louisiana and Virginia as law states, because Indiana and South Carolina were not surveyed in every cycle), so it compares 2025 with the average of the 3 earlier cycles. All analyses are exploratory, and P values are not adjusted for multiple comparisons.

## eMethods. Statistical Methods

### Outcomes and state prevalence

The 8 outcomes were persistent sadness or hopelessness, seriously considering suicide, making a suicide plan, attempting suicide, being bullied on school property, being electronically bullied, being threatened or injured with a weapon on school property (each in the past 12 months), and missing school because of feeling unsafe (past 30 days). For each state, year, and outcome, weighted prevalence was computed with the survey weights, and state years with fewer than 100 respondents were excluded.

### Estimand and test statistic

For each outcome, the analysis used states surveyed in both 2023 and 2025. The change in prevalence from 2023 to 2025 was computed for each state. The test statistic was the unweighted mean change in law states minus the unweighted mean change in comparison states. With 2 periods, this equals the coefficient on the law-state by 2025 interaction in a 2-way fixed-effects model of state prevalence with state and year fixed effects. Interpreting it as a policy effect requires that law and comparison states would have followed parallel trends without the laws.

### Randomization inference

Standard errors are unreliable when only a few states adopt a policy (Conley and Taber; MacKinnon and Webb). P values were therefore computed by exact randomization inference. The law was reassigned to every possible set of the same number of states among the states analyzed for that outcome (816 to 1771 assignments for outcomes with 3 law states among 18 to 23 states, and 190 assignments for attempted suicide, which had 2 law states among 20 states), and the 2-sided P value was the share of assignments whose statistic was at least as large in absolute value as the observed statistic. This procedure assumes that, under no effect, any set of states was equally likely to be the adopting set. Policy adoption was not random, so this assumption may not hold, and the P values should be read as a measure of how unusual the observed difference is among the states studied. Randomization inference based on the coefficient, as used here, can also be unreliable when the adopting states are atypical of the other states (MacKinnon and Webb).

### Confidence intervals

The 95% CI for each outcome was obtained by inverting the randomization test. For each candidate effect on a grid with steps of 0.05 percentage points, the candidate effect was subtracted from the changes in law states and the test was repeated. The CI is the set of candidate effects not rejected at P < .05. This inversion assumes a sharp, constant additive effect, that is, the same change in prevalence in every law state.

### Minimum detectable effects

Power was estimated by simulation within the comparison states only. Every possible placebo set of the same number of states was drawn from the comparison states, a decline of a given size was added to the placebo states, and the randomization test was repeated among comparison states. Power was the share of placebo sets with P < .05. Effect sizes from 0.5 to 12 percentage points were evaluated in steps of 0.25, and the minimum detectable effect was the smallest effect with power of at least 80%. These values depend on the observed variation in state changes and are approximate.

### Global test

An exploratory global test combined 7 outcomes. Attempted suicide was excluded because Indiana did not ask the item, and the test required a common set of states (14 states, including Indiana, Louisiana, and Virginia; 364 assignments). For each assignment, each outcome statistic was divided by the standard deviation of that outcome statistic across all assignments, and the 7 standardized statistics were averaged. The 2-sided P value was the share of assignments with an average at least as large in absolute value as the observed average.

### Sensitivity analyses

Sensitivity analyses removed each law state in turn, removed Delaware, removed Utah, removed the 13 comparison states that enacted laws in 2025, fitted all-year models for 2015 to 2025 with and without 2021 (Table in the main text), and fitted a 2-way fixed-effects model with a law-state by 2025 indicator using all 4 cycles from 2019 to 2025 among states surveyed in every cycle (balanced panel). Results are in eTable 2. All sensitivity analyses and the global test are exploratory.

### Software and reproduction

Analyses used Python, version 3, with numpy and pandas. The state prevalence changes computed in Python were exported, and the primary estimates and randomization P values were recomputed in R, version 4.5.3, with identical results. This check confirms the estimation and inference steps; it does not independently verify the extraction of student records or the weighted state prevalence, which were computed once in Python.

## Notes

### Competing Interest Statement

The authors have declared no competing interest.

### Author Declarations

This study used only deidentified public use files of the combined state Youth Risk Behavior Survey (2015 to 2025), released by the Centers for Disease Control and Prevention at https://www.cdc.gov/yrbs/data/index.html. CDC administers the survey under its institutional review board approval with anonymous, voluntary participation. The secondary analysis involved no contact with participants and no linkage to other data and did not constitute human subjects research under Rush University policy.

